# Real-time Detection of Blast Overpressure Effects on Human Brain Function Using Portable Electroencephalography

**DOI:** 10.64898/2026.11.25.26369003

**Authors:** Alicia Howell-Munson, Brian L. Edlow, Avi Horowitz, Adam Molnar, Walter Piper, James Wright, Pawan Lapborisuth

## Abstract

Repeated low-level blast exposure (LLBE) is associated with cognitive, psychological, and physical symptoms, but evidence of its immediate effects on brain function is lacking. We hypothesized that portable electroencephalography (EEG) detects real-time changes in brain function associated with LLBE. Twelve law enforcement personnel experienced a mean of 11 blasts during a 5-day breaching course (maximum, 3.1 psi). EEG was recorded via headphones before and after breaching and with a portable headset during breaching. Symptoms were monitored using the Neurobehavioral Symptom Inventory (NSI), and balance, reaction time, and working memory were tested via a mobile app. Primary outcomes were changes in delta (3-4 Hz), theta (4-8 Hz), and alpha index (8-13 Hz) compared to baseline. Secondary outcomes were associations between LLBE dose and changes in EEG, symptoms, balance, reaction time, and working memory. The portable EEG headset detected an increase in theta within 5 minutes of LLBE (p = 0.03). Theta increased proportionally to LLBE (p = 0.001), indicating a dose-response relationship. At the end of each day, the theta index was higher than at baseline (+29.5 to +51.9 points, p ≤ 0.02), as was the delta index (+52.6 to +67.7 points, p ≤ 0.01); the alpha index changed minimally (+2.2 to +5.3 points; p < 0.05 on day 3 only). Balance and reaction time worsened relative to baseline (p ≤ 0.03), yet self-reported symptoms did not increase. This study provides proof of principle that portable EEG is a viable tool for monitoring subclinical LLBE effects on brain health.

ClinicalTrials.gov, NCT07783048, https://clinicaltrials.gov/study/NCT07783048

## Introduction

Repeated low-level blast exposure (LLBE), defined as sub-concussive blast overpressure below 4 pounds per square inch (psi), is increasingly recognized as an occupational hazard for military and law enforcement personnel.^1,2^ Individuals training in heavy weapons or explosive breaching may experience hundreds to thousands of blast exposures over their careers.^3-6^ Long-term outcome data link LLBE to cognitive deficits and posttraumatic stress disorder.^7^ However, the acute effects of LLBE are difficult to detect because they are often subclinical, falling below the sensitivity of conventional neuropsychological tests or self-report symptom questionnaires.^6^ As a result, there is ongoing debate about the mechanisms and time-course by which LLBE may alter human brain function.^8,9^

In 2024, the United States Department of Defense (DOD) adopted 4 psi as an interim threshold for blast risk management.^10^ This threshold is supported by a recent study showing changes in memory and electroencephalography (EEG) complexity after training with heavy weapons (i.e., > 4 psi).^11^ However, the biological significance of blast exposures below this level remains uncertain,^6^ as transient elevations in blood biomarkers of brain injury have been observed in individuals with LLBE below 4 psi.^6^ Magnetoencephalography (MEG) has revealed neural slowing in chronically exposed personnel^12^ but is confined to laboratory settings. Portable EEG is more practical, yet an earlier field study needed about 10 minutes to obtain 2 minutes of usable data.^11^ Gaps thus remain in exposure quantification and dose-response modeling.^2^

To address these gaps, we used headphone-based EEG systems to monitor brain function before, during, and after LLBE in 12 operators. Recordings spanned a 5-day explosive breaching course, with helmet-mounted sensors measuring each exposure. Our primary hypothesis was that EEG detects changes in alpha, theta, and delta power, as compared to baseline, at three time-points: 1) during LLBE; 2) within an hour of LLBE; and 3) at course completion. We also tested dose-response relationships between blast overpressure and EEG, cognitive, psychological, and physical outcomes.

## Methods

### Design and Participants

This observational study in Ottawa, Canada collected serial measures of resting-state EEG (MW75 Neuro), in-session EEG (Ops-Core Neuro), self-reported symptoms, blast overpressure (BOP), and tests of balance, reaction time, and working memory (Figure 1A). Baseline tasks comprised a practice round and 2 collection rounds, with a third round if performance varied widely. Intake, morning, and pre- and post-session questionnaires included the Neurobehavioral Symptom Inventory (NSI),^13^ assessing the preceding 2 weeks at intake and current symptoms thereafter, as well as consumption of caffeine, alcohol, and nicotine, sleep hygiene, and perceived stress (Appendix in Supplementary Material). Day 1 provided baseline measures. On days 2-5, EEG snapshots (2 minutes of alternating 20-second blocks of eyes open and eyes closed) and NSI were collected each morning and within an hour before and after breaching sessions; the final daily NSI served as end-of-day NSI. Twelve male operators (median age, 37 years; range, 28-46) from an independent breaching course enrolled in this study.

**Figure 1.**
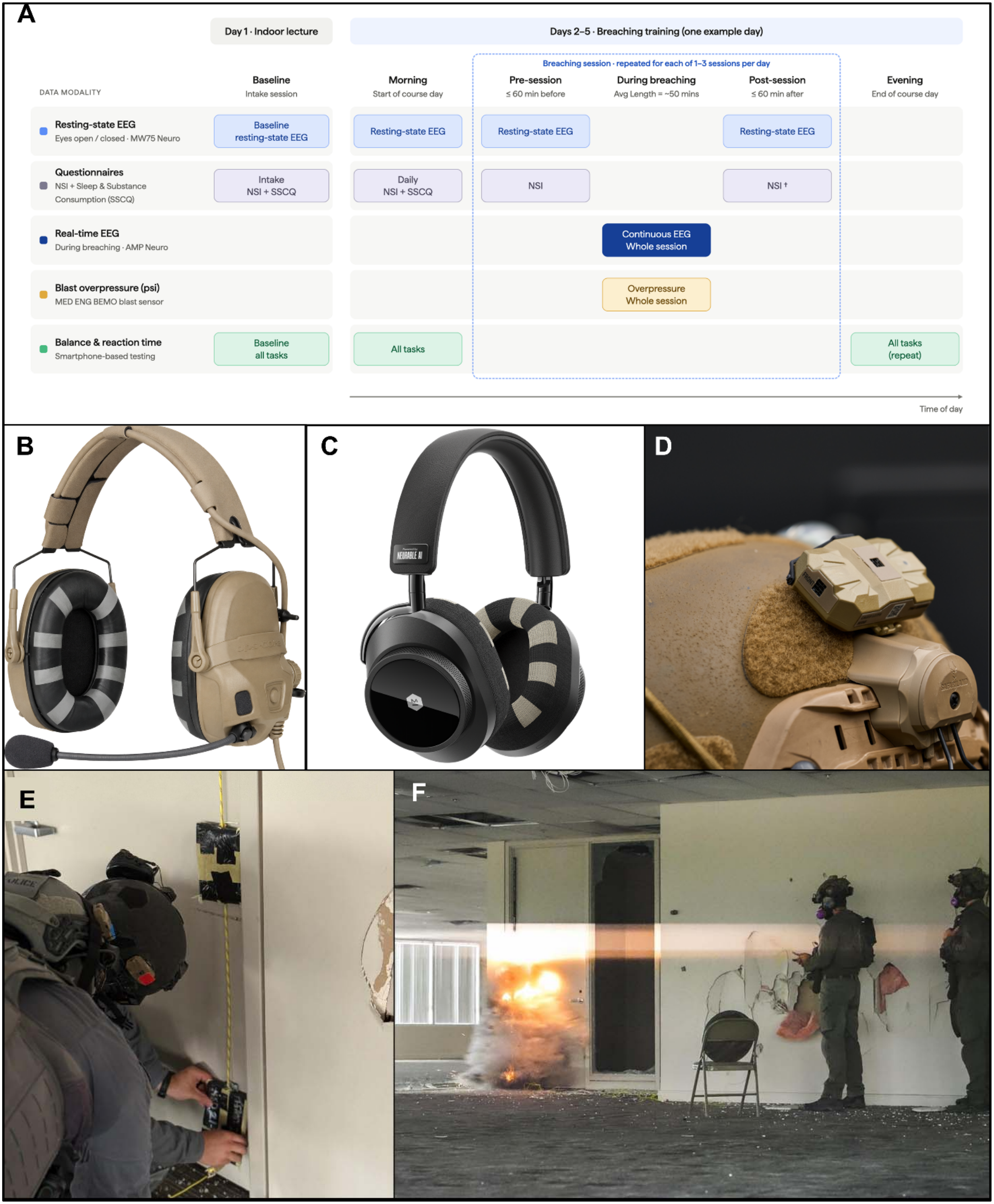
Study design and equipment. **A**, Data collection schedule. On day 1, participants completed the intake questionnaire, a baseline resting-state EEG recording, and baseline balance, reaction time, and working memory tasks. On days 2 to 5, each with 1 to 3 breaching sessions, participants completed a resting-state EEG recording and the NSI each morning and within 60 minutes before and after each session. They also completed the daily questionnaire (NSI with sleep and substance use) and all performance tasks each morning and repeated the tasks each evening. The Ops-Core Neuro headset recorded EEG continuously during each session, and helmet sensors logged blast overpressure. Balance followed the mBESS protocol. **B**, Ops-Core Neuro: a Gentex OPS-CORE Ops-Core headset with 12 Ag/AgCl electrodes added to the earpads, sampled at 500 Hz by a simultaneous-sampling 24-bit ADC; unfiltered data were recorded to removable storage. **C**, MW75 Neuro headset with 12 dry fabric EEG electrodes around the earcups, sampled at 500 Hz by a simultaneous-sampling 24-bit ADC, paired one headset to one computer. **D**, MED-ENG Blast Tracker 4 sensor mounted on a helmet. **E**, An operator setting a charge, with the blast sensor on the right side of the helmet, color coded by the operator’s group. **F**, A training blast, with an operator wearing the Ops-Core Neuro headset. In each breaching round, 3 to 4 operators stood at operational positions beyond the minimum safe distance, and each operator-blast pairing was a direct exposure. ADC, analog-to-digital converter; EEG, electroencephalography; mBESS, modified Balance Error Scoring System; NSI, Neurobehavioral Symptom Inventory.

### Equipment

EEG snapshots were recorded with MW75 Neuro (Figure 1C) at 500 Hz (attenuated 5-100 Hz band-pass and line-noise notch filters applied in post-processing) and converted to multitaper spectra using 4-second epochs stepped every second. Each channel was down-weighted according to its peak-to-peak amplitude relative to 280 µV, and windows were dropped when the weighted artifact score on either side exceeded 0.5. Registered outcomes were normalized to an open-source age-decade dataset (mean, 100; SD, 25).^14^

Ops-core Neuro within-session EEG (Figure 1B) was processed offline (2-100 Hz band-pass, 60-H notch), and ambulatory motion artifacts were corrected using a variant of artifact subspace reconstruction. Windows within ≥1 channel per side below 280 µV peak-to-peak were included. Band power was reported relative to 2-45 Hz power (95% Confidence Intervals (CI) over participants). We compared relative delta, theta, and alpha in the 5 minutes after each blast with the preceding 5 minutes; changes were averaged per participant and tested with exact sign-flip tests.

Blast Tracker 4 sensors (Figure 1D) recorded blast events only when peak overpressure exceeded 0.5 psi; unsensed exposures were assigned 0 psi. All surveys were completed on a Samsung Galaxy Tab S7 tablet. Participants completed performance tests via the Sway Medical mobile app on their own phones or, if they preferred, on the study tablet; each participant used the same device throughout the study.

### Statistical Analysis and Data Description

Preregistered outcomes used paired t-tests and Pearson correlations. Additional linear mixed-effects models used participant random intercepts. We separated eyes-open and eyes-closed segments and analyzed outcomes using eyes-closed segments only. A course-determined shift from seated to standing recordings at an indoor demolition site preceded increases in mean absolute power on day 3; a post hoc indicator adjusted for this change. Longitudinal analyses used the full quality-checked dataset and a conservative tier that retained post-change recordings within participants’ seated power ranges (105/145 datasets retained). We entered sleep and substance use as covariates in EEG and NSI models.

Each participant contributed a mean (SD) of 21.6 (1.4) resting EEG recordings (range, 17-22; 259 total) over 4 to 5 days, of which 20.7 (1.7) passed blind quality review from three reviewers (248 total). 17.3 (2.9) were retained in the conservative tier (208 total). These yielded 7.2 (1.1) pre-post session pairs per participant (87 total; median interval, 66 minutes), 6.8 (1.2) of them from sessions with a direct exposure (81 total; 58 in the conservative tier). Participants completed 20.6 (2.0) NSI surveys (247 total: 12 at intake, 194 pre-post sessions or at the end of the day, and 41 with the daily questionnaire) and 8.8 (0.9) performance test sessions (105 total: 11 day-1 baselines, 47 morning, and 47 evening). Over the 4 days of breaching, each participant was at a breaching position for a mean (SD) of 11.3 (1.8) charges (136 exposures in total), of which 77 produced a Blast Tracker reading (6.4 [1.7] per participant).

## Results

### Feasibility

All 259 EEG snapshots measured via the headphones were analyzable without reported discomfort or discontinuation. Blind review retained 248 recordings (96%) and 87 pre-post pairs (81 exposed; conservative tier, 64 pairs and 58 exposed). Forty-five charges produced 136 direct exposures, 77 sensed (median, 0.72 psi per session; conservative tier, 0.93 psi per session). Across 23 ambulatory Ops-Core Neuro headset recordings (12 participants), a median 99.6% of 2-second epochs passed the amplitude gate after automated artifact correction versus 52.2% without correction.

### Within-Session EEG

In 25 blasts, relative theta was higher in the 5 minutes after blast than before (+0.79 percentage points; 95% Confidence Interval (CI), 0.17 to 1.36; p = 0.03; 9 of 11 participants); relative delta (+0.59; p = 0.31) and alpha (+0.01; p = 0.93) did not differ (Figure 1B).

### Pre- Versus Post-Session EEG, Symptoms, and Balance

Conservative-tier delta and theta index exceeded day 1 at multiple post-exposure time points, reaching +69.5 points by day 5 for delta (95% CI, 39.7 to 99.3, n = 11) and +41.6 points by day 5 for theta (95% CI, 14.1 to 69.1; n = 11); alpha did not change (day 5, +0.9; 95% CI, -5.0 to 6.8) (Supplementary Table 1). Pre-post session relative delta rose with dose (+0.55 percentage points per summed psi; 95% CI, 0.23 to 0.88), likewise with relative theta (+5.2, 95% CI, 2.1 to 8.4), with consistent estimates on the conservative tier and for peak pressure. Relative alpha rose pre-post session overall +2.6 percentage points; 95% CI, 1.3 to 3.9), but not in sessions with peak pressure ≥2 psi (-0.1; 95% CI, -4.4 to 4.1; 8 sessions, 6 participants; +2.7 below 2 psi).

Balance worsened and morning reaction time slowed from day 1 to day 5; working memory did not change (Supplementary Table 1). NSI fell from intake (-9.7 points, p < 0.001; different recall period) and rose slightly pre-post session (+0.5, p = 0.02) but was unrelated to same-day or cumulative impulse (p ≥ 0.11). Sleep was the only covariate associated with NSI (-1.6 points per hour). Adjusting for sleep, caffeine, alcohol, and nicotine did not change EEG results. The summed-dose theta slope was +4.9 percentage points per psi (95% CI, 1.5 to 8.4; full tier).

**Figure 1a.**
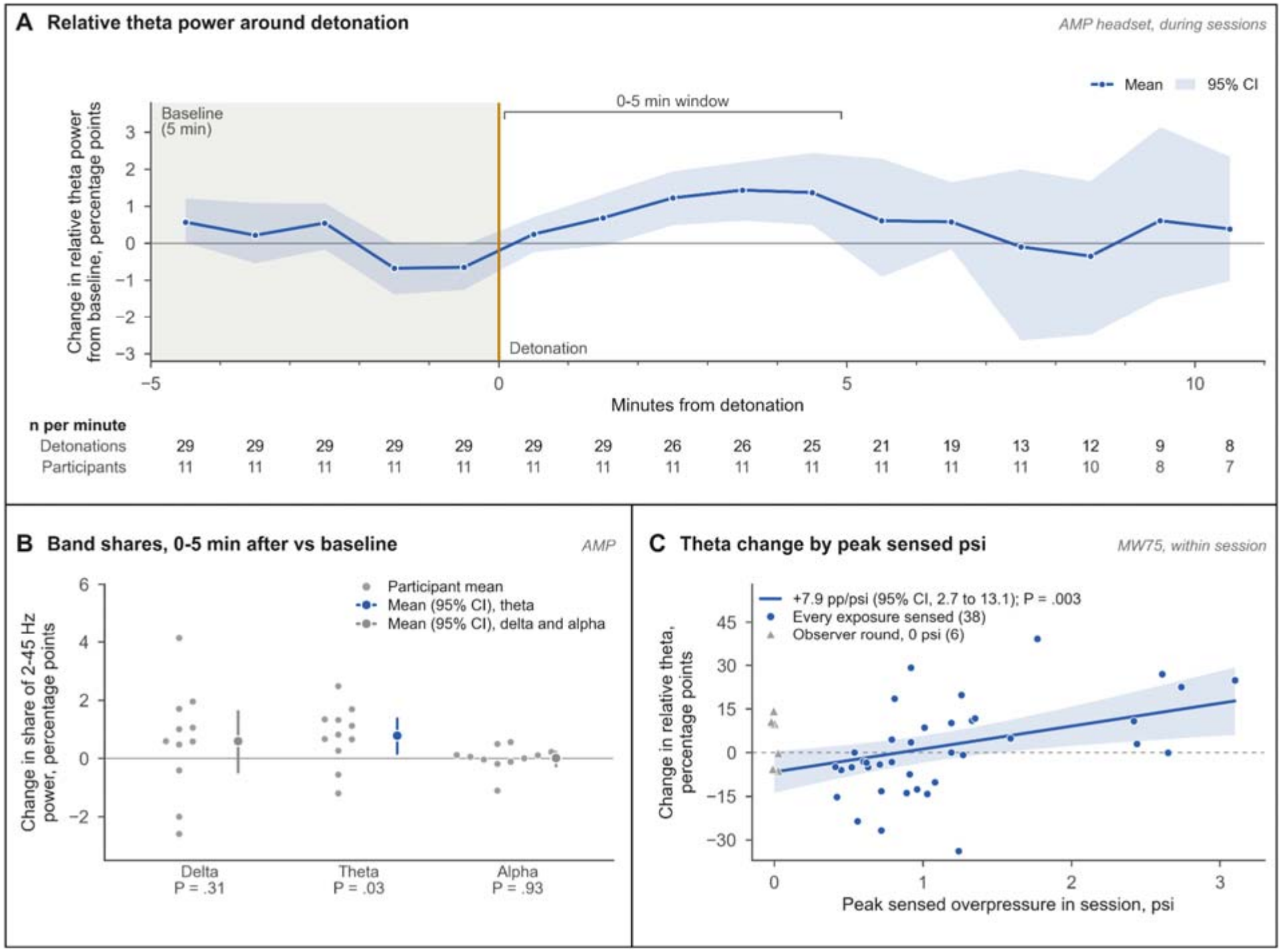
Theta during and after live breaching. Panels A and B, Ops-Core headset recorded during breaching sessions; panel C, MW75 headset 2-minute EEG snapshots. Relative theta is theta’s share of 2-45 Hz power for the Ops-Core and of 4-45 Hz power for the MW75. **A**, Change in relative theta in each minute from each blast’s own 5-minute preblast mean, averaged over 29 blasts (11 participants) with no other exposure in the baseline. A blast stopped contributing 60 seconds before the participant’s next charge, at the end of the recording, or at loss of headset contact. Shading, 95% CI (bootstrap over participants). **B**, Change in each band’s share of 2-45 Hz power, 0-5 minutes after blast vs the 5 minutes before, for 25 blasts (11 participants) free of other exposures across that window. Gray dots, participant means; blue (theta) and gray (other bands), mean of participant means with 95% CI. P values, exact 2-sided sign-flip tests. **C**, Pre-post session change in relative theta by the peak helmet-sensor reading in that session, for sessions in which every direct exposure triggered the sensor (circles, n = 38) and observer rounds at 0 psi (triangles, n = 6; offset horizontally for visibility). Line, linear mixed-model fit with a random intercept per participant; shading, 95% CI.

## Discussion

In this multimodal brain health study of law enforcement personnel undergoing breacher training, we identified immediate, dose-dependent, and sustained electrophysiological changes associated with LLBE. Measurements across three timescales (real-time, hours, and days) consistently identified increased theta power as a potential electrophysiological signature of LLBE, detectable with a portable, headphone-based EEG system. These changes were dose-dependent: as blast overpressure increased, the within-session theta power increased. Balance and reaction time also worsened by the end of the week, consistent with some prior studies.^14,15^ Importantly, EEG changes preceded detection of balance deficits on an app-based task, and participants did not report imbalance on the NSI, suggesting that LLBE-related changes in brain function may precede subclinical neurological deficits.

These electrophysiological findings add to growing evidence that blast exposure is associated with rapid alterations in brain function, even below the DOD’s current 4 psi exposure threshold. All blast overpressure peaks recorded by helmet-mounted sensors were at or below 3.1 psi. Our findings build on a recent Swedish special forces breacher study, in which blast overpressure of 2.3 psi was associated with transient increases in blood biomarkers without cognitive impairment, leading the authors to recommend that 4 psi should be considered a risk-mitigation tool rather than a biological no-effect level.^6^ Our pre-post session dose-response results provide evidence that there is a continuum of effects on human brain function that extends below the 4 psi threshold.^2^

Our cognitive and physical performance results reinforce these electrophysiologic observations. Repeated computerized test scores, like the app-based measures used here, typically improve with practice.^6,15^ Yet despite this anticipated practice effect, we observed that reaction time in breacher trainees was 14.8 ms slower on day 5 than at baseline. Similarly, balance declined from baseline to day 5, consistent with posturographic deficits in experienced breachers.^16^ Fatigue and sleep loss over a training week may contribute, but the electrophysiologic, cognitive, and physical performance results remained statistically significant after accounting for longitudinal effects of fatigue in the linear regression models.

The increase in relative theta power after LLBE is consistent with the EEG slowing commonly reported after mild TBI,^17,18^ and with MEG slowing observed in Canadian Armed Forces members with repeated LLBE.^12^ While the mechanism of theta slowing in repeated LLBE is not established, proposed pathways include axonal strain, stress at tissue interfaces, and vascular deformation with blood-brain barrier perturbation and neuroinflammation.^2,19^ Axonal injury has the most direct link to slowing: in mild TBI, abnormal MEG slow waves arise from cortex deafferented by injury to underlying white matter.^20^ Loss of afferent input generates theta by disinhibiting thalamic relay cells into low-threshold bursting that entrains thalamocortical loops.^21^ In rats, a single mild blast increased relative delta and theta power 1 to 3 months later, alongside loss of inhibitory interneurons,^22^ although no change was seen acutely.

Regarding feasibility and future clinical implementation, we provide proof of principle that portable EEG creates opportunities to investigate LLBE effects on the brain health of operators in the field. Because the EEG sensors sit in a headphone form factor like the hearing protection that operators already wear, monitoring adds little burden. This monitoring may be particularly valuable when effects are subclinical, such as the balance changes in this cohort that were detected via an app but not self-reported on the NSI. Portable EEG may identify changes before symptoms are reported, providing early opportunities for risk mitigation and treatment.^23^

In addition to its small sample size, a notable limitation of this study was the day-3 shift from seated to standing recordings, which required post hoc adjustment and conservative filtering. As a result, the day-5 versus day-1 comparisons are potentially less reliable than the real-time and pre- vs. post-session measurements. The dry EEG technology requires further testing across operational environments. The attenuated 5 Hz highpass filter limited evaluation of delta to the high-delta range (3-4 Hz) across the 5-day training period.

## Conclusion

These portable EEG findings support an immediate, dose-dependent, and sustained link between LLBE and changes in human brain function. Future work requires validation in larger blast-exposed samples, longer serial monitoring with broader cognitive, psychological, and physical endpoints, and correlation of EEG changes with neuroimaging and blood biomarkers.

## Supporting information

Appendix Questionnaires

## Data Availability

Source data and analysis code are available from the corresponding author on reasonable request.

## Transparency, Rigor, and Reproducibility Summary

This observational study was prospectively registered (ClinicalTrials.gov, NCT07783048). Primary outcomes were in-session EEG feasibility and change from day 1 in normalized delta, theta, and alpha power; secondary outcomes were associations of EEG change with blast dosimetry, change in NSI, balance, reaction time, and working memory, and the association of NSI with blast impulse; sleep and substance use were registered covariates. Supplementary Table 1 reports all registered outcomes. The sample (n = 12, all male) was set by course enrollment; no power analysis was performed, and the findings should be regarded as hypothesis-generating.

Deviations from the registration were as follows: (1) analyses used eyes-closed segments only; (2) delta lies below the 5 Hz highpass filter used to limit motion artifact and is reported as high delta (3-4 Hz) in the Supplementary Material, with the filter’s attenuation documented (Supplementary Table S2); (3) dose associations are reported as linear mixed-model slopes with a random intercept per participant rather than Pearson correlations, to account for repeated sessions within participants; and (4) after an unplanned day 3 change in recording conditions (seated to standing, new venue) that preceded an unexplained rise in absolute power, a post hoc indicator was added, and longitudinal outcomes are reported for both the full dataset and a conservative tier restricted to postchange recordings within each participant’s prechange power range.

A reviewer blinded to participant identity and session rated recording quality before outcome analyses using spectrograms of every resting-state recording, with a second reviewer for a subset; 248 of 259 recordings (96%) passed. Blast exposure was measured objectively by helmet sensors; exposures below the 0.5-psi trigger threshold were assigned 0 psi. Robustness was assessed by repeating analyses on both tiers, with summed and peak pressure, with sleep and substance-use covariates, after automated motion-artifact correction of resting-state recordings, and with a 2 Hz high-pass filter; estimates were similar in direction and size. Within-day permutation tests of the relative theta dose slopes (2000 shuffles) gave weaker support p = .02 to .20, depending on dose measure, tier, and permutation scheme), so the dose association should be interpreted with caution. In-session (Ops-Core Neuro) band-power analyses were exploratory, and no correction was made for multiple comparisons.

Analyses were scripted in Python (statsmodels) with an AI coding assistant (Claude Code; Anthropic) under the principal investigator’s direction; the assistant rated no recordings and generated no data. A self-verifying script reproduces every reported estimate from de-identified source data, and the exact version of the signal-processing pipeline used for extraction was archived. Source data and analysis code are available from the corresponding author on reasonable request. The findings require replication in larger, more diverse cohorts with longer follow-up.

P values are unadjusted; the study had no single prespecified primary outcome, and analyses are exploratory. With Holm adjustment within each outcome family, the theta index rise, theta dose-response slopes, relative alpha rise, NSI decline and its association with sleep, and balance decline remained significant; the alpha peak-dose slope, pre-to-post NSI rise, and reaction time change did not.

## Acknowledgements

The authors thank Guild Solutions Group, particularly Shane Foster (Founder) and Jeremy Nash (National Instructor and Program Manager), for facilitating the research team’s access to the training course and supporting study logistics. The authors also thank Hannah Kennedy for her contributions to study organization and data collection, and the participating law enforcement personnel for their time and voluntary participation.

## Statements and Declarations

### Ethical Considerations

This observational study was approved by Advarra IRB (protocol No. Pro00095892). Guild Solutions independently conducted the breaching course according to its standard training procedures and safety guidelines. The research team did not prescribe or modify training activities, blast magnitudes, exposure frequency, or participant positioning.

### Consent to Participate

All participants reviewed and signed an informed consent form approved by the Advarra IRB before participating in the study. Participation was voluntary, and coverage of course fees was independent of research participation. Participants were assigned unique study identifiers to protect their confidentiality. The principal investigator maintained an encrypted, password-protected master key linking study identifiers to participant identities. The principal investigator deleted the master key upon completion of data collection.

