## Supplemental Table 1 for "Real-time Detection of Blast Overpressure Effects on Human Brain Function Using Portable Electroencephalography"

**Supplementary Table 1.** Registered EEG, Symptom, and Performance Outcomes

| Outcome | Estimate (95% CI) | *P* value |
| --- | --- | --- |
| **Theta index, change from day 1**[a] | | |
| Pre-session ($n$ = 12) | +37.2 (13.5 to 61.0) | 0.005 |
| Post-session ($n$ = 12) | +40.5 (15.6 to 65.4) | 0.004 |
| Day 5 mean ($n$ = 11) | +41.6 (14.1 to 69.1) | 0.007 |
| **Alpha index, change from day 1**[a] | | |
| Pre-session ($n$ = 12) | −0.4 (−3.9 to 3.0) | 0.79 |
| Post-session ($n$ = 12) | +3.3 (−1.0 to 7.5) | 0.12 |
| Day 5 mean ($n$ = 11) | +0.9 (−5.0 to 6.8) | 0.74 |
| **Delta index, change from day 1**[a,b] | | |
| Pre-session ($n$ = 12) | +62.5 (35.1 to 90.0) | <0.001 |
| Post-session ($n$ = 12) | +62.4 (29.9 to 94.9) | 0.001 |
| Day 5 mean ($n$ = 11) | +69.5 (39.7 to 99.3) | <0.001 |
| **Relative theta, pre- to post-session, percentage points**[c] | | |
| Mean change, full tier | −2.8 (−5.8 to 0.3) | 0.07 |
| Per psi, summed, full tier | +5.2 (2.1 to 8.4) | 0.001 |
| Per psi, summed, conservative tier | +4.4 (0.7 to 8.1) | 0.02 |
| Per psi, peak, full tier | +7.0 (3.4 to 10.6) | <0.001 |
| Per psi, peak, conservative tier | +6.4 (2.1 to 10.7) | 0.003 |
| **Relative alpha, pre- to post-session, percentage points**[c] | | |
| Mean change, full tier | +2.6 (1.3 to 3.9) | 0.001 |
| Per psi, summed, full tier | −0.7 (−1.8 to 0.3) | 0.17 |
| Per psi, summed, conservative tier | −0.5 (−1.8 to 0.8) | 0.46 |
| Per psi, peak, full tier | −1.4 (−2.7 to −0.2) | 0.02 |
| Per psi, peak, conservative tier | −1.4 (−2.9 to 0.1) | 0.07 |
| **Relative delta, pre- to post-session, percentage points**[b,d] | | |
| Mean change, full tier | −0.36 (−0.69 to −0.02) | 0.04 |
| Per psi, summed, full tier | +0.55 (0.23 to 0.88) | <0.001 |
| Per psi, summed, conservative tier | +0.49 (0.11 to 0.87) | 0.01 |
| Per psi, peak, full tier | +0.73 (0.36 to 1.11) | <0.001 |
| Per psi, peak, conservative tier | +0.68 (0.24 to 1.13) | 0.003 |
| **NSI, points** | | |

| | | |
| --- | --- | --- |
| All later surveys vs intake | −9.7 (−14.3 to −5.2) | <0.001 |
| Pre- to post-session change | +0.5 (0.1 to 0.8) | 0.02 |
| Observer vs exposed rounds, difference | 0.0 (−0.6 to 0.6) | 0.98 |
| Per additional hour of sleep | −1.6 (−2.2 to −1.0) | <0.001 |
| End-of-day NSI vs same-day impulse, $r$[e] | −0.24 | 0.11 |
| End-of-day NSI vs cumulative impulse, $r$[e] | 0.18 | 0.26 |
| **Performance vs day 1 ($n$ = 11)** | | |
| Balance, morning, points | −7.4 (−12.5 to −2.3) | 0.009 |
| Balance, evening, points | −9.3 (−16.5 to −2.2) | 0.02 |
| Reaction time, morning, ms | +14.8 (2.0 to 27.7) | 0.03 |
| Reaction time, evening, ms | +8.4 (−5.9 to 22.7) | 0.22 |
| Working memory, morning, points | +2.0 (−2.0 to 6.0) | 0.29 |
| Working memory, evening, points | +0.3 (−6.1 to 6.6) | 0.93 |
| **Adjusted for sleep and substance use**[f] | | |
| Theta index vs day 1, full tier | +41.9 (22.5 to 61.1) | <0.001 |
| Theta index vs day 1, conservative tier | +36.8 (16.5 to 57.2) | <0.001 |
| Alpha index vs day 1, full tier | +0.4 (−2.6 to 3.5) | 0.78 |
| Alpha index vs day 1, conservative tier | +0.9 (−2.3 to 4.1) | 0.58 |
| Delta index vs day 1, full tier | +68.7 (44.0 to 93.4) | <0.001 |
| Delta index vs day 1, conservative tier | +61.9 (36.4 to 87.4) | <0.001 |
| Relative theta per psi, summed, full tier | +4.9 (1.5 to 8.4) | 0.005 |
| Relative theta per psi, summed, conservative tier | +3.4 (−0.6 to 7.4) | 0.10 |
| Relative theta per psi, peak, full tier | +6.5 (2.7 to 10.4) | <0.001 |
| Relative theta per psi, peak, conservative tier | +5.5 (0.9 to 10.2) | 0.02 |
| Relative alpha per psi, summed, full tier | −0.7 (−1.9 to 0.5) | 0.26 |
| Relative alpha per psi, summed, conservative tier | −0.3 (−1.7 to 1.1) | 0.67 |
| Relative alpha per psi, peak, full tier | −1.4 (−2.8 to −0.1) | 0.04 |
| Relative alpha per psi, peak, conservative tier | −1.3 (−2.9 to 0.4) | 0.13 |
| Relative delta per psi, summed, full tier | +0.53 (0.18 to 0.88) | 0.003 |
| Relative delta per psi, summed, conservative tier | +0.40 (−0.02 to 0.81) | 0.06 |
| Relative delta per psi, peak, full tier | +0.69 (0.29 to 1.10) | <0.001 |
| Relative delta per psi, peak, conservative tier | +0.60 (0.12 to 1.08) | 0.02 |
| Sleep, per hour, theta index, full tier | −10.0 (−18.4 to −1.6) | 0.02 |
| Sleep, per hour, theta index, conservative tier | −8.0 (−16.6 to 0.5) | 0.07 |
| Sleep, per hour, delta index, full tier | −14.6 (−27.5 to −1.8) | 0.03 |
| Sleep, per hour, delta index, conservative tier | −13.2 (−26.1 to −0.2) | 0.047 |

| | | |
| --- | --- | --- |
| Any nicotine, alpha index, full tier | +6.6 (1.0 to 12.2) | 0.02 |
| Any nicotine, alpha index, conservative tier | +6.2 (0.2 to 12.2) | 0.04 |

Abbreviations: NSI, Neurobehavioral Symptom Inventory; psi, pounds per square inch.

[a] Conservative tier. Age-decade normalized index (mean, 100; SD, 25), eyes closed; participant means, paired $t$ tests. Full-tier delta index changes were +80.0 (55.1 to 105.0), +63.6 (30.9 to 96.2), and +87.6 (57.8 to 117.4), respectively (all $P \leq 0.001$).

[b] Delta values come from EEG analyzed with a 5-Hz highpass filter (effectively high delta, 3–4 Hz; Supplementary Table 2) and are compared only with delta under the same filter.

[c] Relative theta and alpha are each band’s share of 4–45 Hz power. Mean change is the mean of participant means (one-sample $t$ test); per-psi estimates are from linear mixed models with a random intercept per participant; full tier, 81 exposed pairs; conservative tier, 58.

[d] Delta’s share of power summed over 2–45 Hz after the 5-Hz highpass filter, so power below approximately 3.5 Hz contributes little (Supplementary Table 2). Estimation as in footnote c.

[e] Pearson correlation over 44 participant-days; end-of-day NSI is the last survey of each day.

[f] Linear mixed models with sleep hours the night before and caffeine servings, alcohol drinks, and any nicotine in the preceding 24 hours as covariates, random intercept per participant, complete cases (index: 217 full-tier and 182 conservative-tier recordings, mean change from day 1 across all later recordings at average covariate values; within session: 76 and 55 exposed pairs). Covariate rows are those reaching $P < 0.05$ in either tier; no other covariate in the index models and no covariate in the within-session models reached $P < 0.05$.
