## Supplemental Table 2 for "Real-time Detection of Blast Overpressure Effects on Human Brain Function Using Portable Electroencephalography"

**Supplementary Table 2.** Attenuation of the 5-Hz Highpass Filter

| Frequency, Hz | Attenuation, dB | Power passed, % |
| --- | --- | --- |
| 2.0 | −67.5 | <0.01 |
| 2.5 | −58.2 | <0.01 |
| 3.0 | −52.7 | <0.01 |
| 3.5 | −18.0 | 1.6 |
| 4.0 | −6.0 | 25 |
| 4.5 | −1.2 | 77 |
| 5.0 | 0.0 | 99 |

Finite impulse response filter (MNE), minimum phase, automatic transition bandwidth, applied in post-processing to the resting-state EEG at 500 Hz. Because EEG power follows an approximately $1/f$ distribution, the attenuated delta band retains measurable power, concentrated in its upper range.
