## Appendix Questionnaires for "Real-time Detection of Blast Overpressure Effects on Human Brain Function Using Portable Electroencephalography"

### Supplementary Appendix

#### A1 Neurable Intake Questionnaire

To be completed prior to any data collection.

* Indicates required question

**1. What is your participant ID? ***

Dropdown • Mark only one oval.

GC201 | GC202 | GC203 | GC204 | GC205 | GC206 | GC207 | GC208 | GC209 | GC210 | GC211 | GC212

**2. What is your age? ***

____________________

**3. What is your handedness? ***

Mark only one oval.

Left | Right | Ambidextrous / both

**4. What gender do you identify as? ***

Mark only one oval.

Man | Woman | Non-binary | Other | Prefer not to say

**5. Over the past 3 months, what has been your typical sleep duration? ***

Dropdown • Mark only one oval.

1-2 hours | 2-3 hours | 3-4 hours | 4-5 hours | 5-6 hours | 6-7 hours | 7-8 hours | 8+ hours

**6. Over the past 3 months, how often have you consumed caffeine? ***

1 cup coffee = 140mg caffeine

Mark only one oval.

Several times a day | Daily | Several times a week | Once a week | Several times a month | Never / rarely

**7. Over the past 3 months, how often have you consumed alcohol? ***

1 alcoholic drink = .5L beer, 150ml wine, 50ml liquor

Mark only one oval.

Several times a day | Daily | Several times a week | Once a week | Several times a month | Never / rarely

**8. Over the past 3 months, how often have you consumed nicotine? ***

Mark only one oval.

Several times a day | Daily | Several times a week | Once a week | Several times a month | Never / rarely

**9. Over the past 3 months, what has been your typical (baseline) stress level? ***

Extremely calm (1) to Extremely stressed (9)

Mark only one oval.

1 | 2 | 3 | 4 | 5 | 6 | 7 | 8 | 9

**10. Over the past 3 months, how many times have you been exposed to blast overpressure? (e.g. breaches, explosive devices, rocket launches, assaults/detonations) ***

Mark only one oval.

0 | 1-2 | 3-5 | 6-10 | 11-15 | 16-20 | 20+

**11. When was the most recent time you were exposed to blast overpressure?**

Example: January 7, 2019

______________________________

### A1 Neurable Intake Questionnaire (continued)

#### Neurobehavioral Symptom Inventory (NSI)

**12. Please rate the following symptoms based on your cognitive state over the last 2 weeks: ***

0 = None – Rarely if ever present; not a problem at all.

1 = Mild – Occasionally present, but it does not disrupt my activities.

2 = Moderate – Often present, occasionally disrupts my activities.

3 = Severe – Frequently present and disrupts activities.

4 = Very Severe – Almost always present and I have been unable to perform at work, school or home due to this problem.

Mark only one oval per row.

| Symptom | 0 | 1 | 2 | 3 | 4 |
|---|---|---|---|---|---|
| Feeling dizzy | ○ | ○ | ○ | ○ | ○ |
| Loss of balance | ○ | ○ | ○ | ○ | ○ |
| Poor coordination, clumsy | ○ | ○ | ○ | ○ | ○ |
| Headache | ○ | ○ | ○ | ○ | ○ |
| Nausea | ○ | ○ | ○ | ○ | ○ |
| Vision problems, blurring, trouble seeing | ○ | ○ | ○ | ○ | ○ |
| Sensitivity to light | ○ | ○ | ○ | ○ | ○ |
| Hearing difficulty | ○ | ○ | ○ | ○ | ○ |
| Sensitivity to noise | ○ | ○ | ○ | ○ | ○ |
| Numbness or tingling on parts of my body | ○ | ○ | ○ | ○ | ○ |
| Change in taste and/or smell | ○ | ○ | ○ | ○ | ○ |
| Loss of appetite or increased appetite | ○ | ○ | ○ | ○ | ○ |
| Poor concentration, can't pay attention, easily distracted | ○ | ○ | ○ | ○ | ○ |
| Forgetfulness, can't remember things | ○ | ○ | ○ | ○ | ○ |
| Difficulty making decisions | ○ | ○ | ○ | ○ | ○ |
| Slowed thinking, difficulty getting organized, can't finish things | ○ | ○ | ○ | ○ | ○ |
| Fatigue, loss of energy, getting tired easily | ○ | ○ | ○ | ○ | ○ |
| Difficulty falling or staying asleep | ○ | ○ | ○ | ○ | ○ |
| Feeling anxious or tense | ○ | ○ | ○ | ○ | ○ |
| Feeling depressed or sad | ○ | ○ | ○ | ○ | ○ |
| Irritability, easily annoyed | ○ | ○ | ○ | ○ | ○ |
| Poor frustration tolerance, feeling easily overwhelmed by things | ○ | ○ | ○ | ○ | ○ |

### A2 Neurable Daily Questionnaire

To be completed daily prior to any data collection.

* Indicates required question

**1. What is your participant ID? ***

Dropdown • Mark only one oval.

GC201 | GC202 | GC203 | GC204 | GC205 | GC206 | GC207 | GC208 | GC209 | GC210 | GC211 | GC212

**2. What was your estimated sleep duration last night? ***

Dropdown • Mark only one oval.

1-2 hours | 2-3 hours | 3-4 hours | 4-5 hours | 5-6 hours | 6-7 hours | 7-8 hours | 8+ hours

**3. Over the last 24 hours, how much caffeine did you consume? ***

1 cup coffee = 250mg caffeine

Mark only one oval.

None | One drink | Two drinks | Three drinks | Four drinks | More than four drinks

**4. Over the last 24 hours, how much alcohol did you consume? ***

1 alcoholic drink = .5L beer, 150ml wine, 50ml liquor

Mark only one oval.

None | One drink | Two drinks | Three drinks | Four drinks | More than four drinks

**5. Over the last 24 hours, how much nicotine did you consume? ***

Mark only one oval.

None | 1-5 cigarettes | 6-10 cigarettes | 11-20 cigarettes (approx. one pack) | 21-30 cigarettes | Over 31 cigarettes

**6. Over the last 24 hours, what is your estimated stress level? ***

Extremely calm (1) to Extremely stressed (9)

Mark only one oval.

1 | 2 | 3 | 4 | 5 | 6 | 7 | 8 | 9

### A2 Neurable Daily Questionnaire (continued)

#### Neurobehavioral Symptom Inventory (NSI)

**7. Please rate the following symptoms based on current your cognitive state: ***

0 = None | 1 = Mild | 2 = Moderate | 3 = Severe | 4 = Very Severe

Mark only one oval per row.

| Symptom | 0 | 1 | 2 | 3 | 4 |
|---|---|---|---|---|---|
| Feeling dizzy | ○ | ○ | ○ | ○ | ○ |
| Loss of balance | ○ | ○ | ○ | ○ | ○ |
| Poor coordination, clumsy | ○ | ○ | ○ | ○ | ○ |
| Headache | ○ | ○ | ○ | ○ | ○ |
| Nausea | ○ | ○ | ○ | ○ | ○ |
| Vision problems, blurring, trouble seeing | ○ | ○ | ○ | ○ | ○ |
| Sensitivity to light | ○ | ○ | ○ | ○ | ○ |
| Hearing difficulty | ○ | ○ | ○ | ○ | ○ |
| Sensitivity to noise | ○ | ○ | ○ | ○ | ○ |
| Numbness or tingling on parts of my body | ○ | ○ | ○ | ○ | ○ |
| Change in taste and/or smell | ○ | ○ | ○ | ○ | ○ |
| Loss of appetite or increased appetite | ○ | ○ | ○ | ○ | ○ |
| Poor concentration, can't pay attention, easily distracted | ○ | ○ | ○ | ○ | ○ |
| Forgetfulness, can't remember things | ○ | ○ | ○ | ○ | ○ |
| Difficulty making decisions | ○ | ○ | ○ | ○ | ○ |
| Slowed thinking, difficulty getting organized, can't finish things | ○ | ○ | ○ | ○ | ○ |
| Fatigue, loss of energy, getting tired easily | ○ | ○ | ○ | ○ | ○ |
| Difficulty falling or staying asleep | ○ | ○ | ○ | ○ | ○ |
| Feeling anxious or tense | ○ | ○ | ○ | ○ | ○ |
| Feeling depressed or sad | ○ | ○ | ○ | ○ | ○ |
| Irritability, easily annoyed | ○ | ○ | ○ | ○ | ○ |
| Poor frustration tolerance, feeling easily overwhelmed by things | ○ | ○ | ○ | ○ | ○ |

### A3 Neurable Cognitive Ratings Questionnaire

To be completed before and after each breaching training session.

* Indicates required question

**1. What is your participant ID? ***

Dropdown • Mark only one oval.

GC201 | GC202 | GC203 | GC204 | GC205 | GC206 | GC207 | GC208 | GC209 | GC210 | GC211 | GC212

**2. When is this form being completed? ***

Mark only one oval.

Pre | Post | End of Day

#### Neurobehavioral Symptom Inventory (NSI)

**3. Please rate the following symptoms based on current your cognitive state: ***

0 = None | 1 = Mild | 2 = Moderate | 3 = Severe | 4 = Very Severe

Mark only one oval per row.

| Symptom | 0 | 1 | 2 | 3 | 4 |
|---|---|---|---|---|---|
| Feeling dizzy | ○ | ○ | ○ | ○ | ○ |
| Loss of balance | ○ | ○ | ○ | ○ | ○ |
| Poor coordination, clumsy | ○ | ○ | ○ | ○ | ○ |
| Headache | ○ | ○ | ○ | ○ | ○ |
| Nausea | ○ | ○ | ○ | ○ | ○ |
| Vision problems, blurring, trouble seeing | ○ | ○ | ○ | ○ | ○ |
| Sensitivity to light | ○ | ○ | ○ | ○ | ○ |
| Hearing difficulty | ○ | ○ | ○ | ○ | ○ |
| Sensitivity to noise | ○ | ○ | ○ | ○ | ○ |
| Numbness or tingling on parts of my body | ○ | ○ | ○ | ○ | ○ |
| Change in taste and/or smell | ○ | ○ | ○ | ○ | ○ |
| Loss of appetite or increased appetite | ○ | ○ | ○ | ○ | ○ |
| Poor concentration, can't pay attention, easily distracted | ○ | ○ | ○ | ○ | ○ |
| Forgetfulness, can't remember things | ○ | ○ | ○ | ○ | ○ |
| Difficulty making decisions | ○ | ○ | ○ | ○ | ○ |
| Slowed thinking, difficulty getting organized, can't finish things | ○ | ○ | ○ | ○ | ○ |
| Fatigue, loss of energy, getting tired easily | ○ | ○ | ○ | ○ | ○ |
| Difficulty falling or staying asleep | ○ | ○ | ○ | ○ | ○ |
| Feeling anxious or tense | ○ | ○ | ○ | ○ | ○ |
| Feeling depressed or sad | ○ | ○ | ○ | ○ | ○ |
| Irritability, easily annoyed | ○ | ○ | ○ | ○ | ○ |
| Poor frustration tolerance, feeling easily overwhelmed by things | ○ | ○ | ○ | ○ | ○ |
